# Analytical sensitivity determines the early-warning advantage of wastewater genomic surveillance: a statewide comparison with SARS-CoV-2 clinical sequencing

**DOI:** 10.64898/2026.12.18.26369777

**Authors:** Rafael Schulman, Frank A. Middleton, Karen L. Gentile, Keith Wilson, Yasir Ahmed-Braimah, Ian Vasconcellos Caldas, Chris Dunham, Dustin T. Hill, Milagros Neyra Blatz, Haley Kappus-Kron, Daryl Lamson, Daniel Lang, Lindsey Rickerman, Dwight J. Hardy, Andrew Cameron, Ian Bradley, Jennifer Surtees, Yinyin Ye, Donald Yergeau, Salomon Amar, Christopher Gobler, Mian Wang, Hyatt Green, Kirsten St. George, David A. Larsen

## Abstract

Wastewater-based epidemiology has become a core component of public health infrastructure^1,2^. Initially developed for pathogen detection^3^, wastewater-based approaches are increasingly being used to characterize pathogen evolution, including the emergence, relative abundance and the diversity of circulating viral lineages^4–8^. These functions have traditionally relied on molecular epidemiology of clinical samples^9^. Although studies demonstrating the utility of wastewater-based genomic surveillance have established its public health value^10,11^, longitudinal comparisons with clinical genomic surveillance remain limited, particularly in how differences in sampling and analytical sensitivity shape performance.

Using three years of concurrent wastewater and clinical genomic SARS-CoV-2 surveillance data from New York State, comprising 16,886 wastewater samples and 82,407 clinical samples, we show that wastewater-based and clinical-based surveillance have high concordance in detection of circulating lineages (Cohen’s κ = 0.72, IQR 0.62–0.81), with wastewater detecting major SARS-CoV-2 lineages a median of 28 days earlier than clinical surveillance. However, we demonstrate that this lead time reverses as per-sample sensitivity decreases. Wastewater sampling was more temporally consistent than clinical genomic surveillance, with sequencing volume less dependent on fluctuations in statewide incidence and wastewater sampling provided broader geographic representation while capturing greater genomic diversity.

Together, these data establish how sampling structure, analytical sensitivity and taxonomic resolution shape the genomic signals recovered by wastewater surveillance; understanding these determinants will be critical to defining when and how wastewater can complement clinical surveillance. This large-scale comparison of wastewater and clinical genomic surveillance, together with the resulting dataset, provides a foundation for evaluating and improving approaches to wastewater-based genomic surveillance as these systems expand to applications in public health and the study of microbial evolution.

## Introduction

Microbial pathogens pose a constantly evolving threat to human health. Historically, surveillance for the emergence and evolution of pathogens has relied on clinical cases; novel pathogens have typically been identified from patient-derived isolates, and subsequent pathogen evolution has been recorded through profiling of clinical specimens collected from patients diagnosed with infection. The sequencing of clinical specimens has expanded rapidly due to increased availability and affordability of massively parallel sequencing methods. The large-scale genomic profiling of microbial pathogens has informed diagnostic approaches^12^, allowed for inference of transmission chains^13^, and improved the detection of emerging antimicrobial resistance^14^. Beyond the clinic, environmental approaches for pathogen surveillance have increasingly provided complementary means of capturing pathogen emergence and evolution. Environmental genomic surveillance includes testing municipal wastewater, which conveniently provides a population-representative approach to monitor pathogens circulating within a community independent of treatment seeking behavior or access to care^15–18^ (Fig. 1). Initially established as a mainstay in the Global Polio Eradication Initiative to detect the presence of virus,^3,19^ wastewater has expanded from detection of a pathogen to have the capacity to track a pathogen’s genomic evolution.

**Figure 1.**
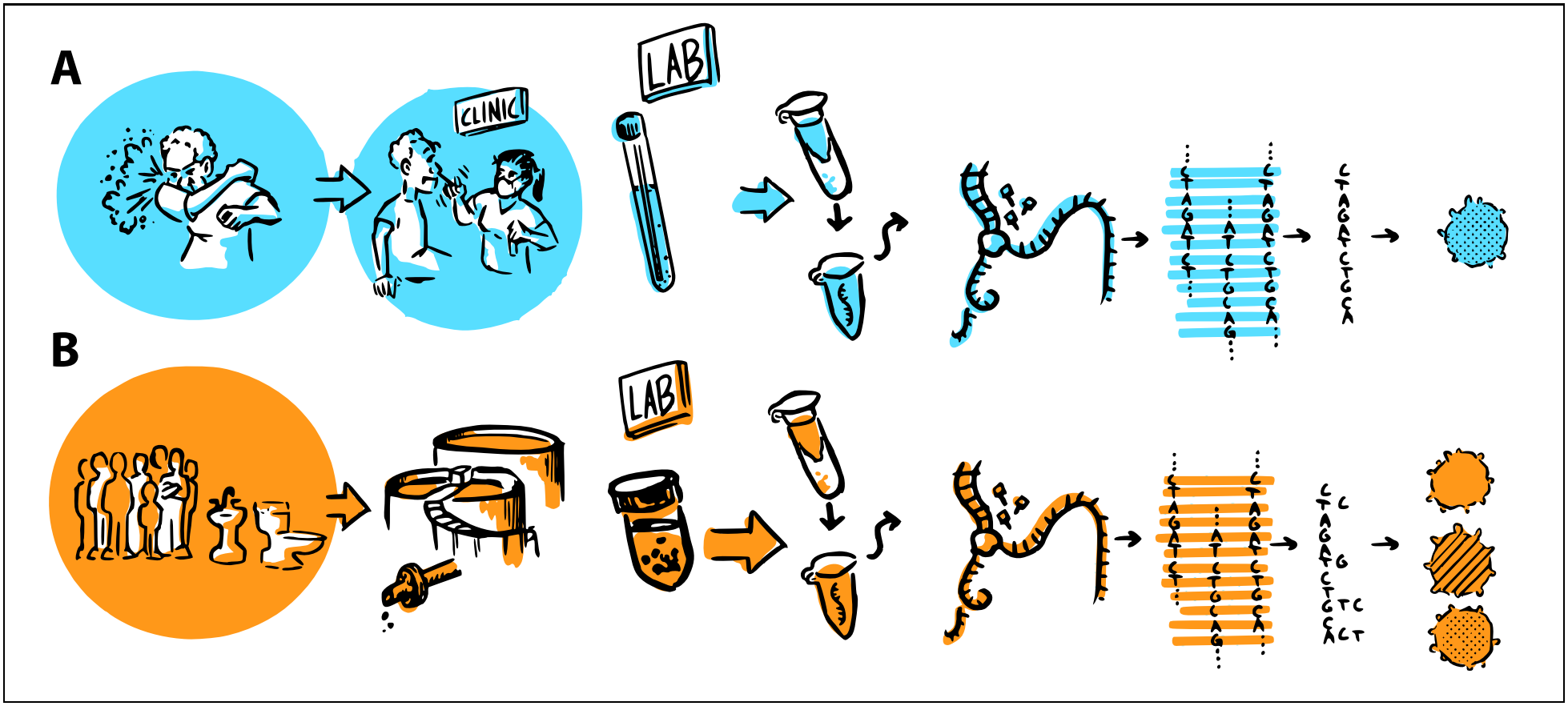
Common Clinical and Wastewater Paradigms for Pathogen Surveillance **A** In clinical surveillance, patient samples are collected in a clinic. Samples are tested, and positive samples may be forwarded to research or epidemiological laboratories for further characterization. For genomic studies, nucleic acids are extracted, and sequencing libraries are prepared and sequenced. After sequencing, sequencing reads are aligned, consensus genomes are built, and mutations are called. If samples provide sufficient genome coverage, viral lineages are determined based on detected constellations of mutations. **B** In wastewater surveillance, wastewater samples are collected at municipal treatment plants and sent to central sample processing facilities. Nucleic acids are extracted and used for viral detection. For positive samples, sequencing libraries are prepared and sequenced, and viral genomes are aligned. Since wastewater represents community level, mixed samples, mutation allele frequencies are calculated (rather than binary presence/ absence from a consensus sequence). The relative abundance of contributing lineages can subsequently be estimated by comparing observed allele frequencies to known circulating clinical lineages.

More recently, the COVID-19 public health emergency catalyzed expansion of both clinical and environmental genomic surveillance at an unprecedented scale. In particular, the rapid growth and use of wastewater-based surveillance established it as a cornerstone of local, national, and international infectious disease surveillance systems for SARS-CoV-2 and its variants. Supported by this unprecedented level of data, SARS-CoV-2 has become a model pathogen for microbial evolution and genomic surveillance,^20,21^ with direct biological relevance to other rapidly evolving RNA viruses^22^ including influenza,^23^ dengue,^24^ and respiratory syncytial virus,^25,26^ as well as epidemiologic implications for DNA viruses, bacterial and fungal pathogens, and antimicrobial resistance genes^27–29^. Thus, the development and refinement of wastewater surveillance catalyzed by SARS-CoV-2 has created new opportunities to capture microbial evolution in real-time, as applications continue to expand to include other pathogens such as influenza, RSV (respiratory syncytial virus), and measles^30–33^.

As the use of wastewater-based infectious disease surveillance extends beyond SARS-CoV-2, understanding how genomic signals observed through wastewater might relate to genomic signals observed through clinical surveillance will be essential for integrating wastewater-based systems into public health practice, as well as applying these systems in studies of microbial evolution. Yet direct comparisons of clinical and wastewater-based systems operating concurrently at scale remain limited. Although recent studies have demonstrated utility of genomic surveillance ^5,8,10,33,34^ there are limited detailed accounts of how characteristics of wastewater-based surveillance systems shape their performance.

Here, we examine and provide to the public data from clinical and wastewater SARS-CoV-2 genomic surveillance systems implemented in parallel in New York State, encompassing nearly three years of concurrent genetic sequencing, including over 16,886 wastewater samples and over 82,407 clinical samples. We characterize the spatial and temporal coverage, geographic representation, genomic diversity, and timeliness of each system. We confirm previous findings of concordance between wastewater and clinical surveillance systems. Importantly, we show that the analytical sensitivity of wastewater surveillance constrains observed performance and utility; user-specified limits of detection of wastewater surveillance systems have a profound effect on the timing of first detections of lineages, and the capture of pathogen diversity. We further demonstrate that wastewater-derived lineage assignments exhibit greater taxonomic ambiguity than clinical assignments, reflecting a fundamental challenge in interpreting mixed-community genomic signals against a taxonomy developed largely from clinical surveillance. By releasing sample-level metadata, raw sequence data, and processed lineage detection data, we provide a resource for evaluating these effects and informing future surveillance strategies. Together, our findings establish key determinants of wastewater-based genomic surveillance performance, informing the design and interpretation of surveillance systems and their expanding applications in public health and microbial evolution.

## Results

### Distinct spatiotemporal sampling dynamics for clinical and wastewater samples

From January 2023 through October of 2025, there were approximately 1.5 million reported clinical cases of SARS-CoV-2 in New York State (Fig. 2A, 2B). In that time period, a total of 82,407 SARS-CoV-2 genomes were sequenced from clinical samples in New York State and deposited in GISAID (Fig. 2C, 2D). Available clinical sequences varied across time and were more abundant during periods of high transmission showing a strong, positive correlation with disease incidence (Pearson r = 0.92, Spearman ρ = 0.93, Supplementary Fig. 1). During this same time period, the New York State wastewater surveillance system generated a total of 16,886 wastewater-derived SARS-CoV-2 genomes (Fig. 2E, 2F). In contrast to the clinical sequences, wastewater was a more consistent source of SARS-CoV-2 genomes during periods of lower transmission. The number of sequenced wastewater samples was still correlated with reported case counts due to sample sequencing success rates (Pearson r = 0.27, Spearman ρ = 0.36, Supplementary Fig. 1).

**Figure 2.**
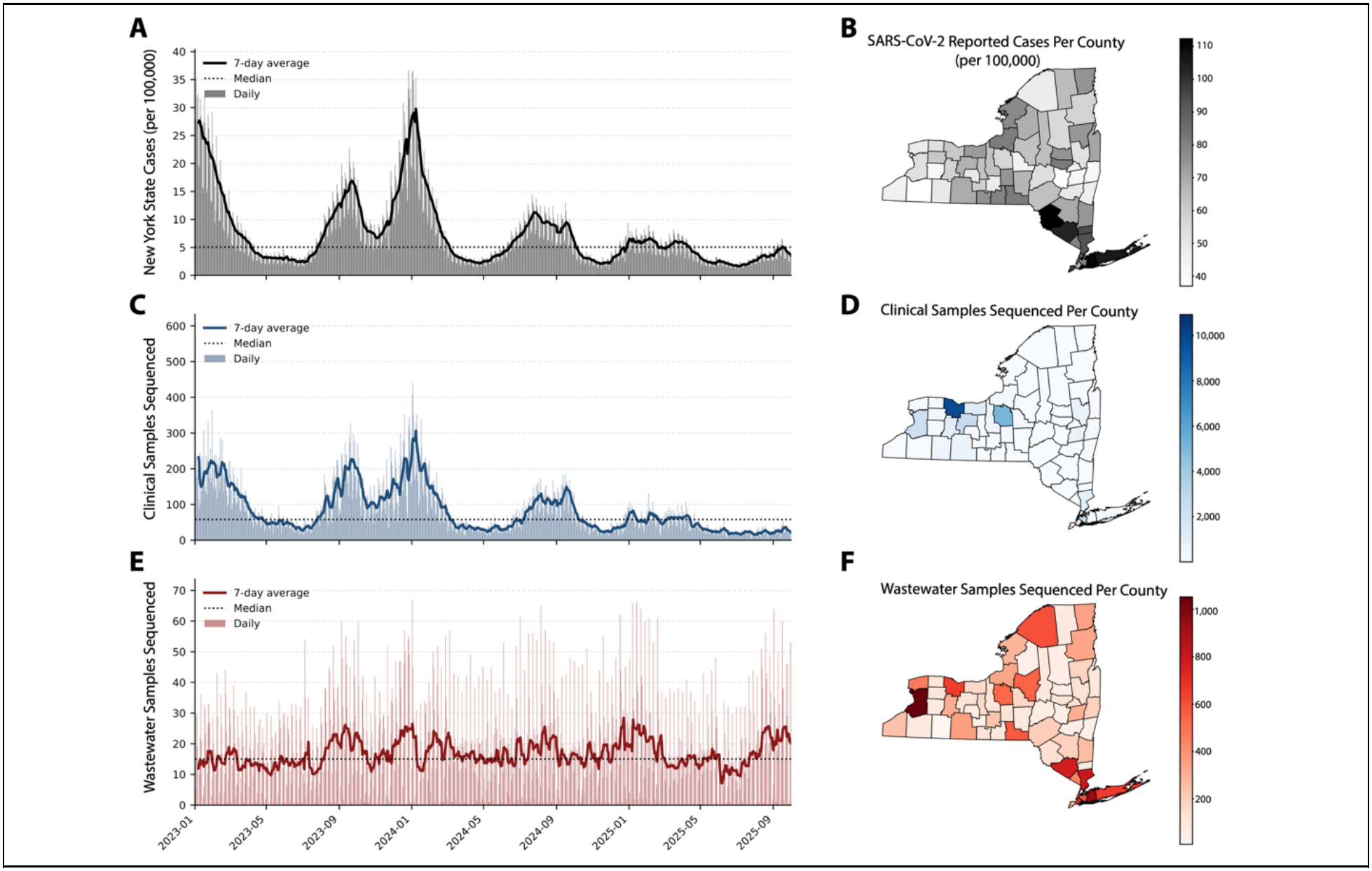
Sampling distribution in clinical and wastewater and clinical surveillance. **A** State-wide SARS-CoV-2 incidence in New York State per week. **B** SARS-CoV-2 cases per county per 100,000. **C.** Sequenced clinical samples in New York State. Date displayed is collection date as reported to GISAID. **D** Sequenced clinical samples per county in New York State. **E** Sequenced Wastewater Samples in New York State. Date displayed is sample collection date. **F** Sequenced wastewater samples per county in New York State

Clinical sequences were also limited geographically, first due to a lack of metadata indicating the county from which the sample came (47% of samples) and second, due to overrepresentation of metropolitan areas of contracted sequencing labs (Fig. 2D). Of the 53% of sequenced samples with county identifiers, more than half came from 3 counties (New York, Monroe, Onondaga). Only 12 of 62 New York State counties contributed more than 1% of sequenced clinical samples. In contrast to clinical sequences, wastewater-derived sequences were more evenly distributed across the state; no county contributed more than 6.5% of total sequenced samples (Fig. 2F, Supplementary Fig. 1) and 33 counties contributed at least 1% to the total sequenced samples.

### Genomic surveillance through wastewater and clinical sequencing agree on successive dominant circulating SARS-CoV-2 genomes, with wastewater detections occurring earlier

From 2023-2025, New York State experienced six distinct surges in COVID-19 incidence (Fig. 2A). Genomic surveillance showed that each surge was characterized by the emergence of one or more distinct SARS-CoV-2 lineages. Clinical and wastewater sequencing detected the same dominant lineages both across the study period and during surges (Fig. 3A–C, Supplementary Table 1). Throughout this comparison, sublineages are aggregated to major lineages, and wastewater lineages are reported using a minimum relative abundance threshold of 0.01. Analysis for this study began in January 2023, during a SARS-CoV-2 surge dominated by the XBB variant. The next surge was fall 2023, which consisted of three co-circulating lineages (FL.1.5.1, EG.5, and HV.1). After a brief lull in cases, the winter of 2024 featured a selective sweep with nearly all cases caused by the JN.1 variant. Mid-2024 featured a summer surge, which predominantly consisted of KP.3.1.1 lineages, as well as a low level of the LB.1, and some residual JN.1 cases but predominantly of KP.3.1.1 lineage. The next case increase, in the 2024-2025 winter, included the XEC lineage and LP.8 cases. The smaller case surge in fall 2025 featured another selective sweep only including one lineage, XFG. Across the 50 most common lineages (as defined by clinical detections), weekly binary detection/non-detection between the two systems had a median Cohen’s kappa (κ) of 0.72 (IQR 0.62–0.81), indicating a high level of agreement (Supplementary Fig 2).

**Figure 3.**
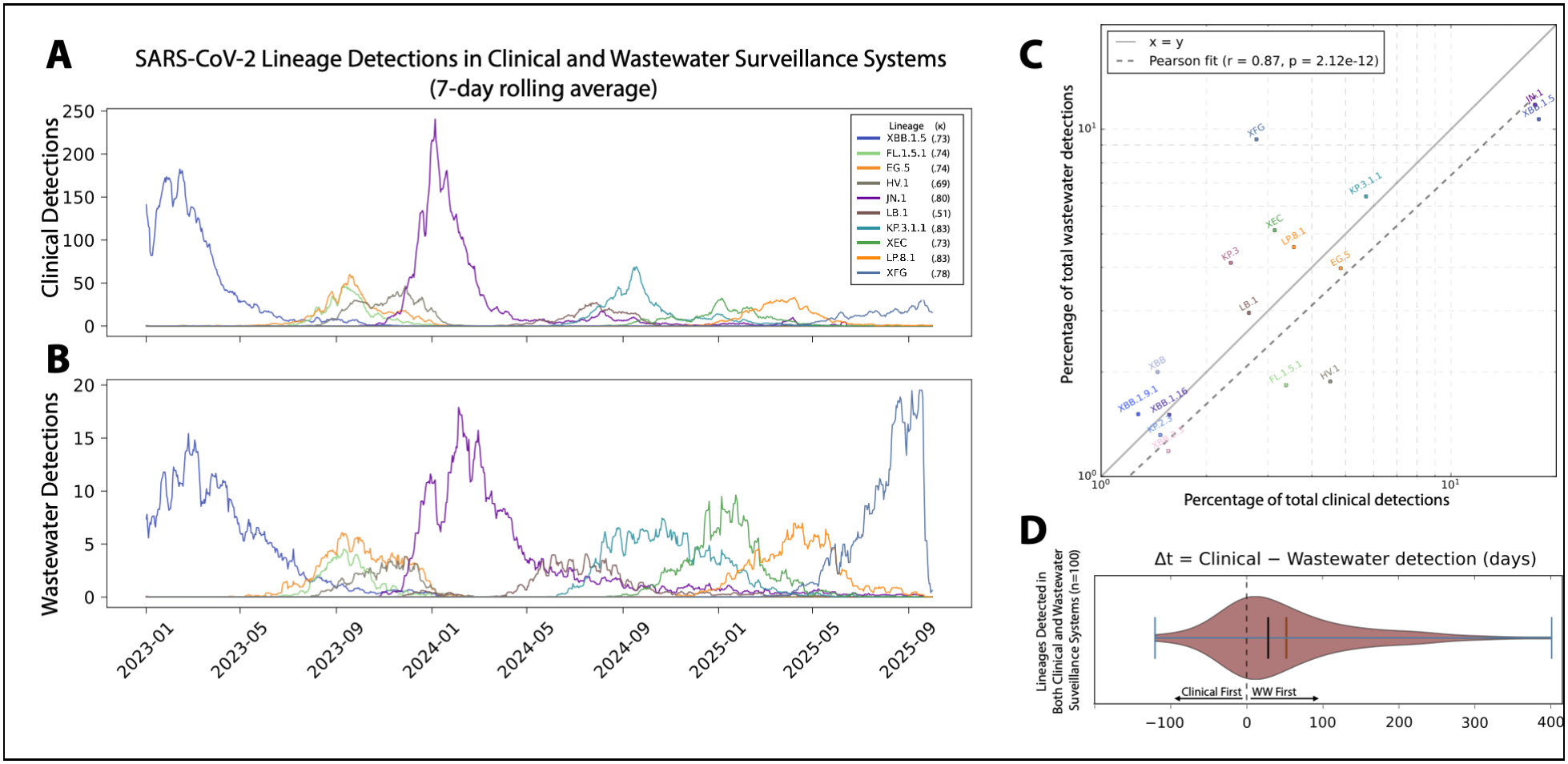
Concordance between clinical and wastewater detection of SARS-CoV-2 lineages. **A** 7-day rolling average of counts of SARS-CoV-2 lineages detected by clinical surveillance. Top 10 most abundant lineages detected by clinical surveillance are displayed. **B** 7-day rolling average of counts of SARS-CoV-2 lineages detected by wastewater surveillance. Lineage counts were weighted by estimated relative abundance within each wastewater sample. A cutoff of 0.01 (1%) relative abundance was required to record a lineage as detected within a sample. Daily weighted sums were calculated before applying rolling average. Top 10 most abundant lineages detected by clinical surveillance are displayed. Cohen’s Kappa between clinical and wastewater detection was calculated on binarized weekly detections for each lineage. **C** Scatter plot of percentage of total observations for common lineages in clinical and wastewater surveillance. Lineages contributing at least 1% total observations in both systems are displayed. Solid line indicates equal prevalence in clinical and wastewater dataset. Pearson correlation calculated on relative detection of the lineage set of the union of the 20 most abundant lineages in the clinical and wastewater datasets. **D** Distribution of first-detection lead time (Δt = date of first clinical detection − date of first wastewater detection) for SARS-CoV-2 lineages detected at nonzero relative abundance in both clinical and wastewater surveillance (N=100). Positive values indicate earlier detection in wastewater; negative values indicate earlier detection in clinical sequencing. Violin width reflects the density of lineages at each lead-time value; solid black line = median (28), brown line = mean (51.9); blue whiskers span the full range. Dashed line at zero marks simultaneous first detection in both systems.

The relative proportions of major SARS-CoV-2 lineages detected in the wastewater and clinical surveillance across the entire study period were strongly correlated (Pearson r = .87, Fig. 3C), with some lineages overrepresented in either clinical or wastewater surveillance systems. Two lineages that were most overrepresented in the clinical dataset compared to wastewater were XBB.1.5 (18% of clinical, 11% of wastewater) and JN.1 (17% of clinical 12% of wastewater). These two lineages dominated the two largest case surges, during which clinical sequencing was most abundant. Their overrepresentation in the clinical dataset likely reflects increased sampling during periods of high transmission. In contrast, XFG lineage appears overrepresented in the wastewater dataset as compared to clinical (2.7% of clinical, 8.5% of wastewater). This was the predominant lineage in the modest, fall 2025 surge. Since wastewater detections were calculated as weighted by per-sample abundance, and sequenced wastewater samples are available regardless of case counts, this likely leads to over-weighting of samples that are dominant during low transmission periods. This inflates XFG detections in particular, since it was the only circulating lineage at time of detection, as compared to other low-transmission time periods at which multiple co-circulating lineages were shared in sequenced samples.

Beyond agreement on which lineages circulated, wastewater sequencing also tended to detect lineages earlier than clinical sequencing. Wastewater detected lineages a median of 28 days earlier than clinical sequencing (IQR: −1 to 87.75 days; Wilcoxon signed-rank test, p = 1.4 × 10⁻⁷; Fig. 3D).

### Analytical sensitivity and taxonomic aggregation shape wastewater surveillance performance

Across 82,407 clinical sequences in our database, a total of 1,671 unique SARS-CoV-2 lineages were detected (Fig. 4A, Supplementary Table 2). Each clinical sample is assigned a single lineage. In contrast, wastewater samples are mixed samples featuring genetic diversity derived from a community of infections. Sequences contain mutations at varying frequencies, reflecting relative contributions of viral lineages circulating in the community. Relative abundances of circulating lineages are estimated by comparing allele frequencies of lineage-defining mutations within the sample against known mutation sets of circulating lineages.^6^ A minimum abundance threshold determines which lineages are observed within each sample. The wastewater results above use a threshold of 0.01, consistent with common practice in the field^6,35,36^. This threshold is tractable for SARS-CoV-2 given its high achievable sequencing depth and the extensive taxonomic scaffolding provided by large-scale clinical genomic surveillance. These conditions may not hold for pathogens with lower sequencing depth or less mature clinical taxonomies. We therefore examined how abundance threshold and taxonomic aggregation affect wastewater system performance.

**Figure 4.**
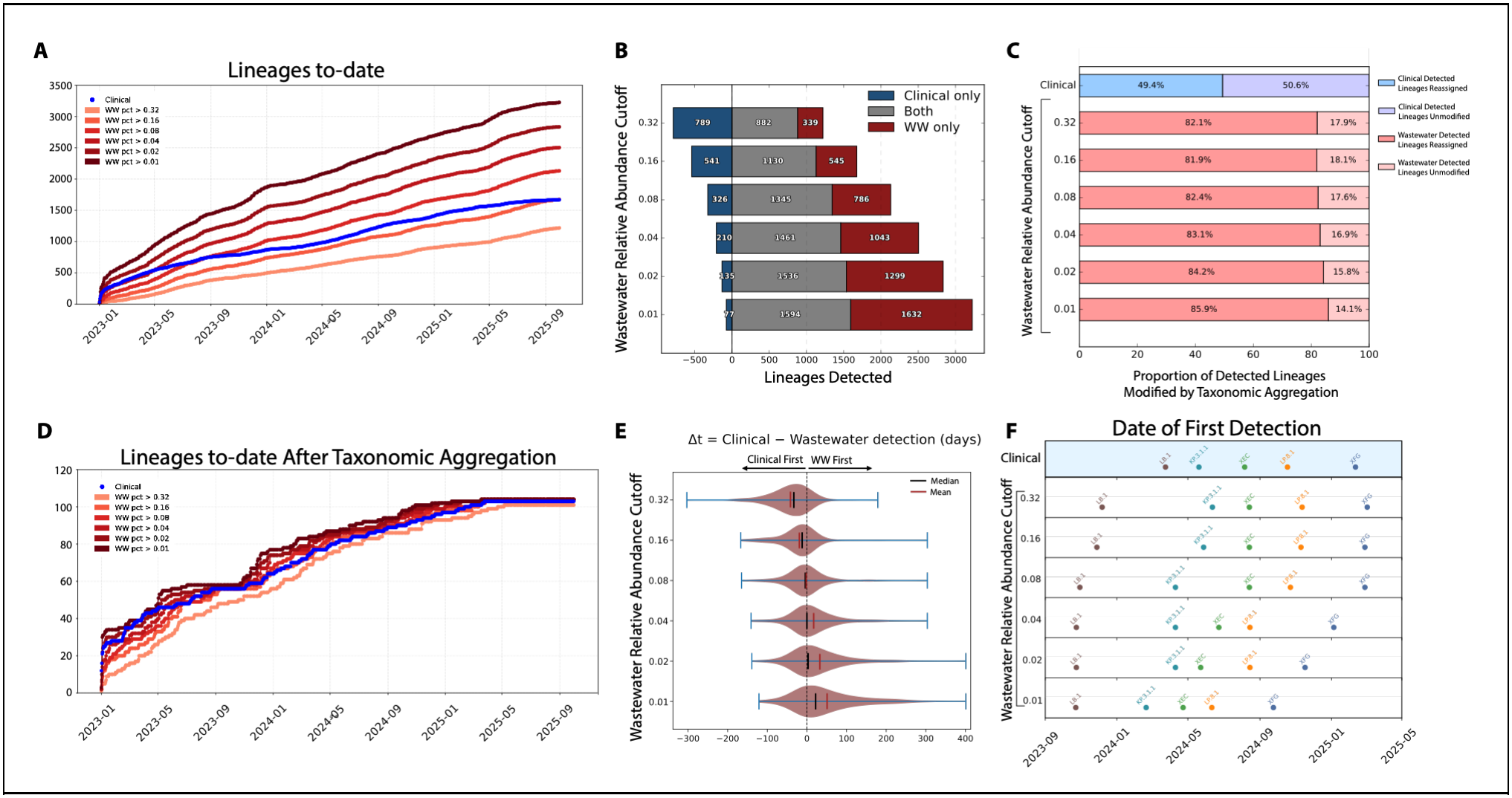
Taxonomy and sensitivity affect diversity and time lead/lag time of lineage detection through wastewater. **A** Lineage richness in clinical surveillance system and wastewater surveillance system across relative abundance cutoffs. Each line represents total unique lineages to date. **B** Overlap of observed lineages between clinical and wastewater systems with varying relative abundance thresholds. **C** Taxonomic Aggregation in clinical and wastewater surveillance system across wastewater relative abundance thresholds. “Reassigned” lineages are those with initially assigned lineage identities that are updated to a parent lineage upon taxonomic aggregation. “Unmodified” lineages are lineages for which initial assigned lineage already matches a parent lineage, and is therefore unchanged upon taxonomic aggregation. **D** Lineage richness in clinical surveillance system and wastewater surveillance system across relative abundance cutoffs, after lineage aggregation. Each line represents total unique lineages to date. **E** Per-lineage difference in first observation between clinical surveillance and wastewater surveillance, across all wastewater relative abundance thresholds. Date of first observation is calculated after lineage aggregation. Only lineages seen in both systems are included. Rightward shifts represent lineages seen in clinical surveillance first, Leftward shifts indicate lineages seen in wastewater sequencing first. **F** Date of first detection for five dominant lineages that emerged in the course of this study. First observation determined after lineage aggregation.

To assess the effect of abundance threshold on real-world wastewater lineage detection, we evaluated six minimum abundance thresholds (0.01, 0.02, 0.04, 0.08, 0.16, 0.32). At thresholds of 0.01, 0.02, 0.04, and 0.08, the wastewater system detected at least 400 lineages more than the clinical system (Fig.4A, Supplementary Table 2). At 0.16, the systems detected approximately the same numbers of lineages (1,675, as compared to 1,671 in clinical), whereas at 0.32, wastewater detected approximately 450 fewer lineages.

Although the 0.16 cutoff had a similar number of total detected lineages in the wastewater system as the clinical system, the systems differed in the specific lineages detected: there were 1,130 lineages detected in both systems, 541 lineages only detected in clinical, and 545 lineages only detected in wastewater. In contrast, at 0.01 cutoff, all but 77 of the lineages detected in clinical sequences were detected in wastewater, indicating that lower thresholds do capture more clinically-confirmed circulating diversity. At this cutoff, the wastewater system detected an additional 1,632 lineages not seen in the clinical system.

We also considered how differences in taxonomic resolution affect clinical and wastewater systems. Taxonomic aggregation is often necessary for consistent lineage reporting; for example, sublineages such as EG.5.1.4 or EG.5.1.1 may be assigned to their parent lineage EG.5. We observed that wastewater lineages required taxonomic aggregation more frequently than clinical lineages detected through clinical sampling. At all minimum abundance thresholds, over 80% of detected wastewater lineages underwent lineage reassignment following aggregation, compared with less than 50% of clinical lineages (Fig. 4C). Following aggregation, lineage richness were similar between the two systems and across thresholds: clinical sampling detected 103 major lineages, compared with 99-104 across wastewater thresholds.

Changes to the minimum abundance threshold had a profound effect on the first observation of post-aggregation lineages (Fig. 4E, Supplementary Table 2). At the most tolerant minimum abundance threshold (0.01), wastewater surveillance detected lineages a median of 28 days earlier than clinical sequencing (IQR: −1 to 87.75 days; Wilcoxon signed-rank test, p = 1.4 × 10⁻⁷). This lead-time advantage narrowed at a minimum abundance threshold of 0.02 (median 4 days earlier; IQR: −6 to 61.5; p < 0.001), and was lost at 0.04 (median difference of 0 days; IQR: −11 to 40.25; p = 0.048) or 0.08 (median 4 days later; IQR: −24.25 to 13.5; p = 0.121). At more stringent thresholds, the direction reversed: clinical sequencing detected lineages significantly earlier at minimum abundance thresholds of 0.16 (median 12.5 days earlier; IQR: 0 to 39; p < 0.001) and 0.32 (median 32 days earlier; IQR: 8 to 63; p < 0.001).

Five major lineages dominated five distinct 2024 and 2025 surges (KP.3.1.1, LB.1, XEC, LP.8.1, and XFG), all of which were first observed during this study period. At the highest minimum abundance threshold (0.32), four out of five lineages were seen in the clinical system first (Fig. 4E). At each successive lower minimum abundance threshold at least one lineage is seen earlier than the previous threshold. At a minimum abundance threshold of 0.04, all five lineages are seen in the wastewater system before the clinical system. At 0.01, all five lineages are detected in wastewater at least one month prior to their first detection in clinical sampling.

## Discussion

Across New York State, genomic signals of SARS-CoV-2 in wastewater reflected the evolution of SARS-CoV-2 detected through clinical sampling approaches. The wastewater system provided more robust spatial and temporal sampling, captured greater lineage diversity, and provided a time-lead advantage. Consistent with previous reports, we found that wastewater-based systems detect a greater diversity of lineages than seen in clinical sequencing^6–8^, but our findings demonstrate that the time lead and diversity advantages afforded by the wastewater system are predicated on the per-sample relative abundance threshold.

Our findings focus specifically on SARS-CoV-2, a pathogen robustly shed into municipal wastewater with well-established protocols for nucleic acid extraction and validated analytical pipelines for sequence analysis. The scale of the COVID-19 pandemic response enabled comparison against an unusually extensive clinical genomic surveillance system. Nevertheless, as wastewater-based epidemiology expands beyond SARS-CoV-2 to broader applications in infectious disease surveillance, these findings provide a foundation for evaluating how sampling and analytical choices shape performance across pathogens.

### Distinct Sampling Dynamics

Clinical sampling was subject to spatial and temporal sampling constraints that may be circumvented by wastewater surveillance. The differences in temporal and geographic sampling in our study reflect fundamental functional constraints of implementing genomic surveillance systems. If a clinical sample is available, which is dependent upon treatment seeking behavior and healthcare access, clinical sampling requires participation of health care facilities for sample handling, processing, and analysis. As a result of these challenges, clinical sampling primarily occurs through major medical centers, which tend to be in large metropolitan areas leaving gaps in population representation^37^. Although clinical sampling can be conducted at remote sites, such as is required for tracking isolated outbreaks or new pathogens, this is cost-intensive and difficult to scale. For pathogens which have at-home tests available, infections causing mild or asymptomatic infections, or pathogens for which patients do not commonly seek medical care, biospecimen availability is limited^38^. This has a direct impact on the ability to capture circulating diversity^39^; our data show clinical database likely oversamples pathogens during times of high transmission (e.g. XBB.1.5 and JN.1), leading to redundant or inefficient sampling.

In contrast, the deployment of wastewater-based sequencing requires coordinated effort between wastewater treatment plants and central processing laboratories, which, as was the case in New York State, is typically easier to scale geographically. Wastewater treatment plants do not treat waste from rural and even some suburban communities, however there is growing evidence that wastewater treatment plants are representative of communities connected to them, independent of individual sewer status^40^. Furthermore, wastewater surveillance is highly equitable in covering the diverse populations across a state^41^. In our study, we sequenced wastewater-derived viral genomes from every county in New York State. Although centralized coordination is required, this framework is easily scalable. Also, since wastewater reflects hundreds or thousands of infections, it is potentially a more cost-efficient way to capture standing viral diversity. Although a detailed cost-analysis is beyond the scope of this work, the wastewater system involved sample processing of less than one quarter of the samples than the clinical system.

### Lineage first-detection is constrained by sequence quality

In our study, the wastewater surveillance system provided a lead-time over clinical surveillance for detection of emerging variants, with a median of 28 days across lineages when using the minimum abundance threshold of .01, as is similar to previous reports^5,6,42^. Major clinically relevant lineages that emerged were all first detected in the wastewater surveillance system, but time-lead and benefits in wastewater are abrogated as we raised the per-sample relative abundance threshold; in the setting of lower sensitivity (higher threshold), the median lead time across viral lineages favored clinical surveillance, and the first detection of all major clinically relevant lineages occurred in the clinical surveillance system.

The effective sensitivity of wastewater-based genomic surveillance systems is influenced by sequencing depth and coverage, and particularly coverage of variable regions of the genome^43^. Sequencing depth and coverage are driven by how much pathogen is in the wastewater and the laboratory methods used to capture that pathogen. Sample handling and laboratory methodologies employed for sample collection including enrichment of target pathogen, nucleic acid purification, genome amplification, and sequencing all have a large impact on the ability wastewater-based surveillance system sensitivity, and therefore ability to provide early warning of pathogen emergence. Additionally, fundamental biological and physiological properties of diverse pathogens constrain the lower limit of detection. Different pathogens have different shedding dynamics from infected hosts into the wastewater system^44^, including quantity (how much pathogen is shed) and source (urine, feces, saliva, skin shedding, etc.).

For applications of wastewater-based genomic surveillance to pathogens beyond SARS-CoV-2, careful consideration of each component of this processing workflow is critical. For example, in our study of SARS-CoV-2, a tiled amplicon approach was effective for covering the entire genome, including the highly variable and often lineage defining S gene. However, for some pathogens, alternative amplification and sequencing approaches, such as long read sequencing, may be more effective for capturing variable regions of the genome and enable the advantages we observed in this study.

### Taxonomy and clinical references

In addition to laboratory methods, the analytical framework used to describe and define pathogen evolution is a critical component of wastewater-based genomic surveillance of pathogens. For SARS-Cov-2, a taxonomic nomenclature has provided a framework for global surveillance in both clinical and wastewater specimens^45^. The SARS-CoV-2 taxonomic approach enables effective public health communication about clinically significant emerging lineages, while also implicitly describing likely phylogenetic relationships between current and past circulating lineages. In the context of wastewater, taxonomic approaches have enabled interpretation of genome-wide signals into discrete subpopulations within mixed samples^6^. Fundamentally, the taxonomic approach is enabled by global clinical surveillance and its utility in wastewater-based genomic surveillance is therefore predicated on the availability of clinical surveillance data. Because current lineage-deconvolution methods rely on reference phylogenies and lineage-defining mutations established largely through clinical genomic surveillance, their ability to characterize wastewater populations depends on the continued availability and updating of these reference resources. However, to enable expansion of wastewater-based genomic surveillance with less extensive reference clinical scaffolding, we need alternative ways to identify meaningful evolutionary change in pathogens. For example, we have previously shown that fluctuations in diversity reflect changes in viral transmission, and critically that these changes can be measured through taxonomy free, nucleotide-based diversity metrics^4^. Others have also developed reliable bioinformatic tools that can detect signals of evolving pathogen genomes without relying on extensively maintained clinical surveillance libraries^5,42,46^.

## Conclusions

Clinical and wastewater pathogen surveillance each offer distinct advantages in molecular epidemiology. Robust clinical surveillance systems allow for the identification of specific infected individuals, deployment of traditional contact tracing, and isolation of live pathogens for biological study. However, timely outbreak detection and response, and confident determination of freedom from disease in unaffected regions, require robust sampling coverage over space and time. Our findings demonstrate that wastewater-based systems can provide this coverage, enabling timely and comprehensive detection of viral genomic diversity. Our results also show that the interpretability of wastewater-derived genomic signals depends on genome recovery and on the reference frameworks available to assign biological meaning to the diversity recovered. Together, these results support the continued expansion of wastewater-based genomic surveillance, alongside the development of laboratory and bioinformatic tools to complement existing clinical surveillance frameworks.

## Supplementary data

**Supplemental Table 1:** Detection counts of each lineage and first detection in clinical system and wastewater system across cutoffs, taxonomically aggregated

**Supplemental Table 2:** Detection counts of each lineage and first detection in clinical system and wastewater system across cutoffs, not taxonomically aggregated

**Supplementary Figure 1.**
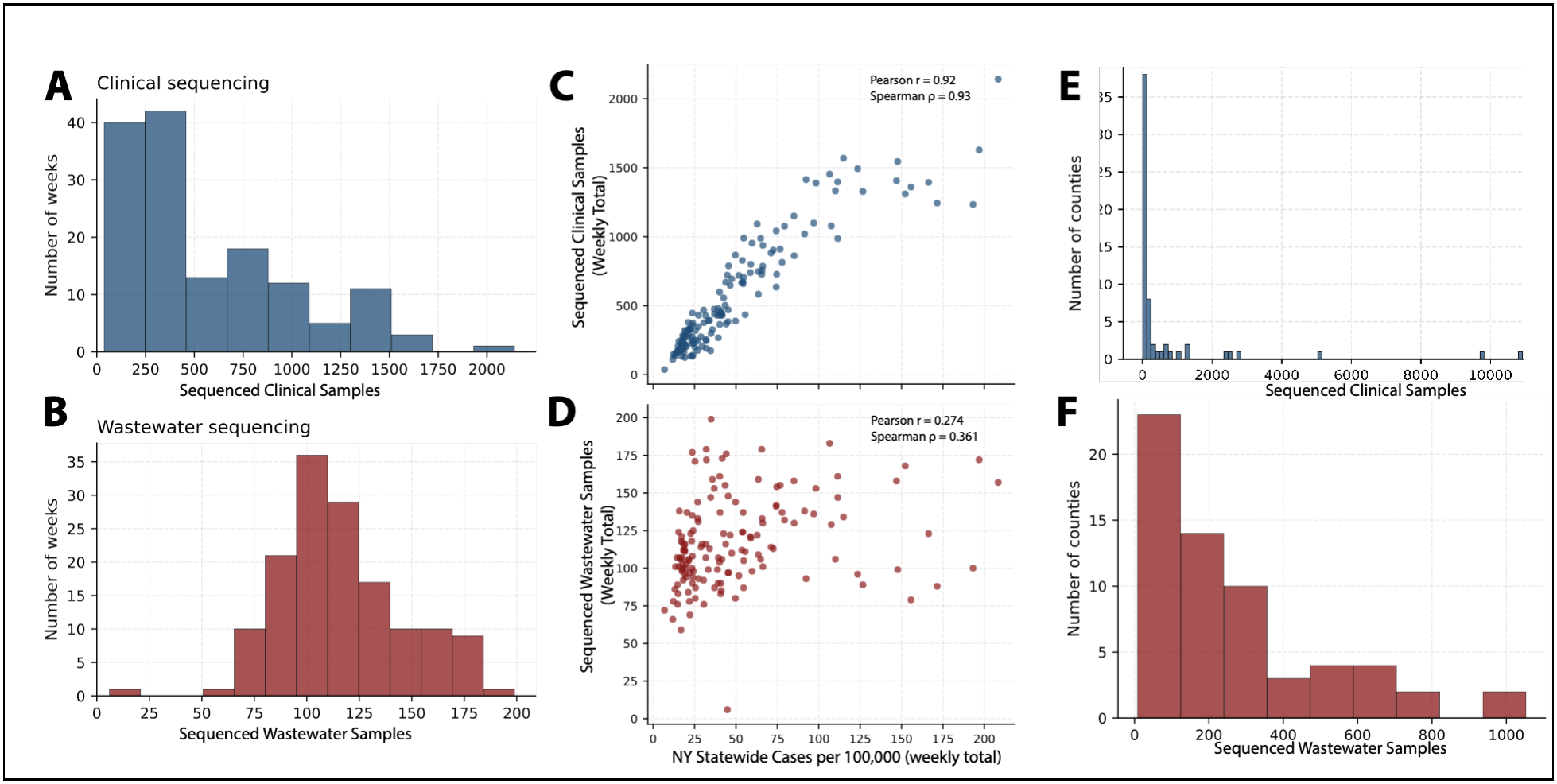
Sampling in wastewater and clinical sequencing surveillance. **A** Counts histogram of weekly sequenced sample count of sequenced clinical samples in New York State. Date is recorded as collection date as reported to GISAID. **B** Counts histogram of weekly sequenced sample count of sequenced wastewater genomes. Date is recorded as wastewater sample collection date. **C** Scatter plot of weekly reported cases of SARS-CoV-2 on the x axis, and sequenced clinical genomes on the Y axis. **D** Scatter plot of weekly reported cases of SARS-CoV-2 on the x axis, and sequenced wastewater genomes on the Y axis. **E** Counts histogram of sequenced clinical samples per county in New York State. Samples without specified county are not included. **F** Counts histogram of sequenced wastewater samples per county in New York State.

**Supplementary Figure 2.**
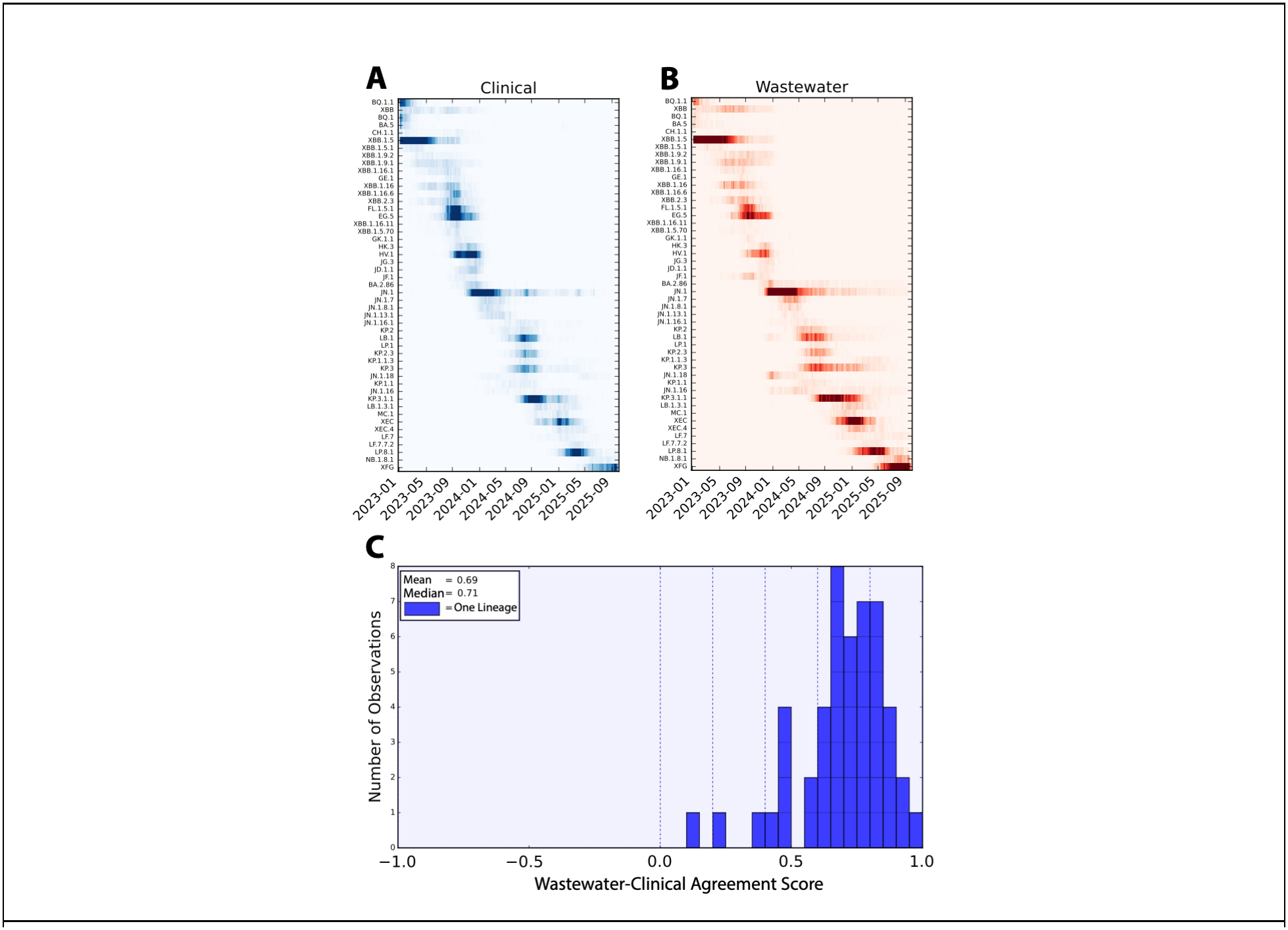
Weekly detection intensity for the top 50 clinically-detected SARS-CoV-2 lineages (excluding the "Other" aggregation category), shown side-by-side for comparison across surveillance systems. Panel A shows weekly clinical specimen counts; Panel B shows the weekly summed relative abundance of wastewater detections exceeding the 0.01 (1%) relative abundance threshold. In both panels, lineages are ordered top-to-bottom by the date of peak smoothed clinical detection. Color intensity is scaled independently for each panel to the 0.5th–99th percentile of its respective values to limit the influence of outliers; clinical and wastewater intensities are therefore not directly comparable in magnitude, only in relative timing and presence/absence across the study period. **C** Distribution of Cohen’s kappa coefficients quantifying weekly detection agreement between clinical and wastewater surveillance, calculated independently for each of the top 50 clinically-detected lineages (excluding "Other"). For each lineage, presence/absence was binarized per calendar week in each system — clinical presence defined as ≥1 specimen detected that week, wastewater presence defined as summed weekly relative abundance exceeding the .01 threshold — and Cohen’s kappa was computed on the resulting paired weekly binary series. Vertical lines indicate the mean (solid) and median (dashed) kappa across all lineages. Shaded background regions denote standard qualitative agreement thresholds (Landis & Koch, 1977): disagreement (κ ≤ 0), slight (0–0.20), fair (0.20–0.40), moderate (0.40–0.60), substantial (0.60–0.80), and almost perfect (0.80–1.00) agreement.

## Methods

### Clinical Lineages

Clinically detected SARS-CoV-2 lineages analyzed in this study were retrieved from the GISAID database. Samples in GISAID are uploaded by sequencing laboratories that collect samples directly from healthcare facilities or alternatively are sourced from asymptomatic screening programs. To retrieve genomes, we used the GISAID interface to download lineage assignments, sampling dates, and location metadata for all samples with “New York” specified as the location of sample collection. In addition to the GISAID interface, we utilized GISAIDR^47^ to programmatically download samples from the GISAID. After retrieving all New York State SARS-CoV-2 entries in GISAID, data was filtered to include only dates within the timeframe of the study.

### Wastewater Lineages

Wastewater detected SARS-CoV-2 lineages, and their associated relative abundance estimates, were retrieved from the New York State Wastewater Surveillance Network (NYSWWSN). The NYSWWSN was initially established in 2020,^48^ and expanded to include sequencing for SARS-CoV-2 positive samples beginning in 2023. Extraction, sequencing, and bioinformatic pipeline protocols for each sample are detailed in the methods in Hill et al 2025. Briefly, wastewater samples were collected from wastewater treatment plants from across New York State. Each water sample was shipped to one of five facilities for nucleic acid extraction and SARS-CoV-2 detection. Extracted nucleic acids for SARS-CoV-2 positive samples were then sequenced at one of five sequencing facilities, which conducted sequencing on either the Genexus Integrated Sequencer. Any sequences with less than 20x coverage across at least across 50% of the genome were discarded. Subsequently, lineage detection and relative abundance estimation was performed with the Freyja demixing algorithm.^6^ Freyja compares the allele counts of each base at all sites across the SARS-CoV-2 genome to lineage-barcodes that specifies the defining sets of mutations for all known SARS-CoV-2 lineages. The output is a per-sample estimation of the relative abundance of each lineage contained within that wastewater sample, with a relative abundance within the range of 0-1.

### New York State SARS-CoV-2 Case Data

SARS-CoV-2 case incidence data for New York State was accessed through the New York State Department of Health data portal.^49^ After data download, case data were restricted to the study period spanning January 1, 2023 through October 1, 2025. Only rows for county-level reporting were retained, to avoid double-counting cases reported for regions or state-wide.

### Temporal Sampling Comparison

Daily counts were computed for New York State reported cases, GISAID downloaded clinical samples, and wastewater genomic data. For clinical genomes, the “date” column was used, which specifies specimen collect date. For wastewater, “sample_collect_date” was used. All datasets were pre-filtered to only include samples associated with the study period. Missing dates were filled with zeros to create continuous daily series. The 7-day rolling average was computed for visualization. For computing correlation between sequenced samples and clinical cases, daily counts were aggregated to weekly counts with Monday as the start of the week. Pearson and Spearman correlations were computed for weekly clinical cases relative to clinical and wastewater sequenced samples.

### Spatial Sampling Comparison

Per-county case counts were recorded for each county in New York State, as well as per-county counts of GISAID downloaded, and sequenced wastewater samples. GISAID clinical samples without county-level metadata were not included in this analysis.

### Major lineage observations over time

To select lineages for visualization of lineage counts over time, we selected the top 10 most common lineages observed across the study period.

Clinical: To generate lineage counts over time, daily counts of clinical samples assigned each lineage were computed. Prior to computing counts, lineages were aggregated to their parent lineage using a lineage aggregation key (as described in “Taxonomic Aggregation” below). Zero counts were added for dates with no observations. A 7-day rolling average was then applied.

Wastewater: To generate lineage counts over time, daily counts of wastewater samples with detections of each lineage were computed. Counts were weighted by their relative abundance within the wastewater sample (with a maximum value of 1). A minimum abundance threshold of .01 was applied. Prior to applying the cutoff or computing counts, lineages were aggregated to their parent lineage within each sample using a lineage aggregation key (as described in “Lineage Aggregation” below). A 7-day rolling average was then applied. The smoothed time series was plotted using the colors assigned in the lineage key.

Agreement between clinical case detections and wastewater surveillance detections was quantified using Cohen’s Kappa coefficient. Weekly detection values in each system were aggregated and binarized (presence = 1, absence = 0), and Kappa was calculated independently for each lineage using sklearn.metrics.cohen_kappa_score in Python.

### Lineage proportion across the dataset

To compare observation of each lineage relative to the full dataset, we compared percentage of total observation for all lineages seen in at least 1% of both clinical and wastewater datasets. For clinical lineages, total observations were counted for each lineage (after lineage aggregation), and counts were converted to percentage of total dataset. For wastewater, lineage aggregation was performed, followed by a minimum per-sample relative abundance threshold of .01. Then, for each lineage, a “weighted” total observation was calculated as the sum of all per-sample relative abundance estimations for that lineage. The percentage of the total dataset was calculated by dividing the weighted total observation of the lineage by the sum total weighted observation for all lineages. Pearson correlation coefficients were calculated for lineages included in the scatter plot, i.e., the union of the 20 most abundant lineages in the clinical and wastewater datasets, excluding lineages with zero abundance in either dataset. Log₁₀-transformed relative abundances were used to compute the correlation and fit the regression line.

### Curation of “Taxonomic aggregation key”

A SARS-CoV-2 taxonomic aggregation key was generated to map individual PANGO lineages to higher-level variant groups used for analysis and visualization. Because dominant SARS-CoV-2 variants are more clinically and epidemiologically meaningful than the thousands of individually designated PANGO lineages, we aggregated lineages into a smaller set of higher-level variant groups for analysis and visualization. This aggregation required defining which lineages constitute a named variant group and reconciling this against the full, continually expanding PANGO lineage nomenclature. This taxonomic aggregation key was used both to quantify the extent to which lineages detected in each surveillance system were reassigned upon aggregation, and to perform the aggregation itself for comparing lineage-level detections between systems. We therefore generated the key as follows.

Anchor lineages (the lineages defining each variant group and its associated color) were identified from CDC’s SARS-CoV-2 Variant Proportions dataset (data.cdc.gov, dataset ID jr58-6ysp), which reports the set of lineages individually named (rather than folded into a parent lineage or an aggregate "Other" category) in U.S. clinical surveillance. Anchors were defined as all Omicron-descended lineages (B.1.1.529 and its numeric or alphabetic-alias descendants, including recombinant "X"-prefixed lineages) individually reported in this dataset as of March 1, 2025, with B.1.617.2 (Delta) retained as an additional anchor to capture residual detections of this lineage early in the study period.

All PANGO lineages designated as of December 2, 2025 (cov-lineages/pango-designation, commit 490db5d) were obtained from the Pango Network lineage designation repository. Each lineage name was resolved to its fully unaliased form using the repository’s alias key (e.g., resolving compressed or recombinant lineage names to their full ancestral lineage path). Each lineage was then programmatically assigned to its most specific (nearest) ancestor among the defined anchor lineages, such that a sublineage nested under multiple anchors (e.g., under both a broader parent group and a more specific descendant group) was assigned to the most specific matching group. Lineages with no ancestor among the defined anchors were categorized as "Other."

### Taxonomic Aggregation

This Taxonomic aggregation served as a preprocessing step for several of the conducted analyses. Observed lineages were merged to reassign lineage names to match the appropriate parent lineage using a manually curated lineage key. Observed lineages that already had a parent lineage in the key maintained original lineage assignment. For wastewater samples, if observations of the same parent lineage were present within a sample after aggregation, all relative abundance values for that lineage were summed to provide a single relative abundance value for that lineage within the sample.

### Total lineages seen over time/ Lineage richness

Total number of unique pangolin lineages to-date was calculated for each date across the study period. For wastewater, each cutoff of .32, .16, .08, .04, .02, and .01 was applied as filters prior to computing lineages to-date. This calculation was done on the raw lineage assignments, and on lineage assignments after taxonomic aggregation.

### Lineage overlap

The full set of lineages observed in the clinical system was compared to the full set of lineages observed at each wastewater minimum abundance cutoff. Lineages observed only in clinical, only in wastewater, or in both was recorded.

### Time difference across lineages

After taxonomic aggregation for both clinical datasets and wastewater datasets, the first detection date was recorded for each lineage seen in the clinical dataset and the wastewater dataset at six different abundance cutoffs (.32, .16, .08, .04, .02, .01). For each abundance cutoff, the time difference between first clinical observation and first wastewater observation was calculated. At each cutoff, only lineages observed in both that cutoff and the clinical dataset were recorded. The median and interquartile range of the time difference were calculated at each cutoff, and a one-sample Wilcoxon signed-rank test was used to evaluate whether the median time difference differed significantly from zero, with ties (lineages detected on the same date in both systems) excluded from the test. Additionally, date of first observation for five lineages that were dominant in 2024 and 2025 (KP.3.1.1, LB.1, XEC, LP.8.1, and XFG), were recorded.

## Data Availability

### Unprocessed data

Unprocessed wastewater sequencing data used in this study are on NCBI Sequence Read Archive for the BioProject for the New York State Wastewater Surveillance Network at https://www.ncbi.nlm.nih.gov/bioproject/?term=PRJNA896605

SARS-CoV-2 clinical sequences and associated per-sample metadata are available directly from GISAID via EPI SET https://doi.org/10.55876/gis8.260731fw (EPI_SET_260731fw). Alternatively, sequences and metadata may also be requested from the corresponding author, provided the requester holds or obtains a valid GISAID membership, consistent with GISAID’s Database Access Agreement.

### Pre-processed data

Processed data is available at https://github.com/rafischulman/SARS-CoV-2_WW_Clinical_Comparison. For the wastewater system, this includes per-sample lineage relative abundance detection, per-sample metadata (such as collection date, SARS-CoV-2 PCR detection level, extraction facility), and sewershed metadata (such as facility location and population served.) For the clinical system, this includes samples per county and state-wide totals of lineage detections per-day.

## Code Availability

All analysis code associated with this manuscript is available on the Github Repository: https://github.com/rafischulman/SARS-CoV-2_WW_Clinical_Comparison

## Acknowledgements

This study was supported by the CDC’s ELC Program, NYS Unique Federal Award Number NU50CK000516 (NYS Epidemiology and Laboratory Capacity for Prevention and Control of Emerging Infectious Diseases). Additional support was made possible by the Environmental Public Health Tracking (EPHT) grant. This project was also made possible by the CDC’s Environmental Public Health and Emergency Response Program (NYS Unique Federal Award Number NUE1EH001341, NYS Environmental Public Health Tracking Network Maintenance and Enhancement to Accommodate Sub-County Indicators).

We thank the following institutions for major contributions to SARS-CoV-2 genomic surveillance in New York State deposited on the GISAID database (>1,000 clinical specimens): the Centers for Disease Control and Prevention, Division of Viral Diseases, Pathogen Discovery; the University of Rochester Medical Center (URMC Labs); the NYC Department of Health and Mental Hygiene, Public Health Laboratory; the NYU Langone Health Molecular Microbiology Laboratory; SUNY Upstate Medical University; the Wadsworth Center, New York State Department of Health; the University at Buffalo Genomics and Bioinformatics Core; Ginkgo Bioworks (Clinical Laboratory / XpressCheck and Concentric); the Respiratory Viruses Branch, Division of Viral Diseases, Centers for Disease Control and Prevention; the Laboratory Branch, Coronaviruses and Other Respiratory Viruses Division, National Center for Immunization and Respiratory Diseases, Centers for Disease Control and Prevention; the Uhlemann Laboratory, Columbia University Irving Medical Center; and the Genomics Core Laboratory, New York Medical College.

We also thank the following institutions for contributing additional specimens to GISAID (<1,000 clinical specimens): the Pandemic Response Lab; the Departments of Pathology and Medicine, New York University School of Medicine; the MSHS Pathogen Surveillance Program; Aegis Sciences Corporation; the Lauring Lab, University of Michigan, Department of Microbiology and Immunology; the Clinical Microbiology Laboratory, NewYork Presbyterian Hospital/Columbia University Irving Medical Center; the MSK Microbiology Lab; PrimBio Research Institute, LLC; Biotia; the Division of Viral Diseases, Centers for Disease Control and Prevention; the CEIRS Data Processing and Coordinating Center, Center for Research on Influenza Pathogenesis; the US Air Force School of Aerospace Medicine; the Grubaugh Lab, Yale School of Public Health; the Naval Medical Research Center, Biological Defense Research Directorate; Columbia University; the Delaware Public Health Lab; the Department of Laboratory Medicine and Pathology, University of Washington; the Clinical Virology Laboratory; the Connecticut State Public Health Laboratory; the Northwestern University Center for Pathogen Genomics and Microbial Evolution; the VT-Molecular Diagnostics Laboratory, Fralin Biomedical Research Institute; the OHSU Molecular Microbiology Laboratory; the UW Virology Lab; the Infectious Disease Program, Broad Institute of Harvard and MIT; HealthQuest Esoterics; and Arizona State University.

